# Integrated Psychosocial Care Plan for Comorbid Depression in Breast Cancer Patients in Low-Resource Settings - Research Programme Protocol

**DOI:** 10.64898/2026.12.18.26370835

**Authors:** Nasim Chaudhry, Parveen Ali, Tayyeba Kiran, Maria Panagioti, Karina Lovell, Zia Ul Haq, Duolao Wang, Binafsha Manzoor Syed, Roman Kislov, Helen Brooks, Saeed Farooq, Siham Sikander, Rakhshi Memon, Muhammad Nasir, Amy Blakemore, Andrea Cipriani, Lucie Byrne-Davis, Zainab F. Zadeh, Mohsin H. Alvi, Bushra Shah, Muhammad Atta Asif, Dileep Kumar, Aneela Maqsood, Madiha Hashmi, Nashi Khan, Adnan A. Jabbar, Ahmad Ijaz Masood, Ali Razaque, Aliya Shaima, Amira Shami, Amjad Ali, Ayesha Isani, Ghulam Haider, Hayat Sasoli, Irum Sabir Ali, Rao Atiq Anwar Khan, Nusrat Husain

## Abstract

**Background:** Breast cancer is the leading cause of cancer death among women worldwide, with Pakistan having one of South Asia’s highest rates. One-third of survivors report comorbid depression and anxiety, making psychosocial support alongside cancer care a priority. This programme aims to co-develop, implement and evaluate the effectiveness of culturally adapted integrated psychosocial care for breast cancer survivors with depression in Pakistan.

**Methods:** The programme consists of seven overlapping workstreams (WS): (i) clinical and cost-effectiveness evaluation of an adapted, culturally sensitive integrated psychosocial care plan (n=26,376), using a three-phase sequential, multiple assignment, randomised trial (SMART) in health facilities across Pakistan. This includes low-intensity guided self-help, high-intensity cognitive behaviour therapy called Moving on After Breast Cancer Plus (Moving on ABC Plus) and Moving on ABC Plus with adjuvant antidepressants. The primary outcome is depression remission at 48 weeks (WS1, WS4); (ii) Development of an implementation plan for future scale-up of the evidence-based approach through qualitative process evaluation (WS2); (iii) Co-development and evaluation of a community and social media campaign for prevention and early identification of breast cancer (WS3); (iv) Continuous engagement with policymakers and other stakeholders to support policy implementation (WS5); (v) Research and clinical capacity strengthening in Pakistan and partner countries (Afghanistan, Nepal, Bangladesh, Sri Lanka and Nigeria), including support for six PhD and ten MPhil students and training for a large number of early-career researchers in implementation research and psychosocial care (WS6); and (vi) Development and pilot testing of a standardised breast cancer registry, based on WHO guidance, to improve surveillance in Sindh province in Pakistan (WS7).

**Conclusion:** This programme will provide evidence on the clinical and cost-effectiveness of an integrated psychosocial care plan for breast cancer survivors with depression, while generating scalable and policy-relevant evidence to improve mental health and cancer outcomes in low-resource settings.

## INTRODUCTION

Breast cancer is the most common malignancy among women globally. In the GLOBOCAN 2018 estimates, it accounted for approximately 2.1 million new diagnoses and was the leading cause of cancer-related death among women worldwide (1). Survival disparities between high-income countries and low- and middle-income countries (LMICs) reflect challenges in timely detection and access to treatment (2, 3). In Pakistan, published evidence highlights breast cancer among younger women and limitations in the available evidence base, reinforcing the need to strengthen breast cancer research and services (4). Alongside the physical burden of cancer, depression among breast cancer patients imposes additional costs on patients, families and healthcare systems (5), underscoring the importance of addressing psychological as well as clinical and economic needs.

The patient interval—the time between symptom recognition and first healthcare consultation—is influenced by social, psychological and cultural factors, including limited knowledge, fear, negative beliefs about cancer and low social support (3). Where organised early detection services are limited, recognition of symptoms and timely help-seeking become particularly important (2, 3). Research in Turkey and Malaysia has examined the relationship between health beliefs and screening behaviours, changes in screening beliefs, and the effects of awareness campaigns (6–8). Community and mass media campaigns have also been evaluated in Australia and the United Kingdom (9, 10). The Australian community education campaign improved knowledge of cancer symptoms (9), while the UK breast cancer campaign was associated with increased referrals to breast care services (10). These findings support the use of awareness initiatives while highlighting the importance of evaluating their effects on both help-seeking and service demand. To promote early presentation, it is essential to address the social, psychological and cultural determinants that prolong the patient interval (3). Equally important is the development of multimodal campaigns that use popular social media platforms to engage patients, families and caregivers in conversations about breast cancer, coping, treatment and support. Existing research documents the use of social media for breast cancer education, online social support, and promotion of cancer screening and early diagnosis (11–13).

The World Health Organization’s Global Breast Cancer Initiative provides a framework for strengthening breast cancer care (14). Within this framework, attention to psycho-oncology offers an opportunity to integrate physical and psychosocial support across the breast cancer pathway, particularly in LMICs (15). This is particularly urgent given the high prevalence of psychological comorbidities among breast cancer patients: a systematic review and meta-analysis estimated the global prevalence of depression at 32.2% (14) , and a separate systematic review documented a substantial burden of anxiety (16). These conditions have implications for patients’ well-being and survivorship. A meta-analysis found that depression was associated with breast cancer recurrence, all-cause mortality and cancer-specific mortality, while anxiety was associated with recurrence and all-cause mortality (17). Psycho-oncology aims to reduce psychological suffering and support patients’ participation in care and quality of life (15, 18). However, access to psychosocial cancer care remains inadequate, particularly in LMICs. Strengthening psycho-oncology capacity, incorporating psychosocial care into oncology training, and ensuring adequate resource allocation are therefore essential (15).

Existing survivorship research often focuses on isolated rehabilitation interventions targeting a limited set of outcomes (19). Systematic reviews and meta-analyses have examined psychological treatments, including cognitive behaviour therapy (CBT), and reported benefits for psychological health among breast cancer patients and survivors (20, 21). However, the multifaceted and evolving needs of breast cancer survivors require a comprehensive approach to rehabilitation, with individualisation fundamental to appropriate care (19). Evidence on individual interventions alone is therefore insufficient to determine how best to combine and sequence support for different survivorship needs. This evidence also needs to be contextualised for LMICs, taking account of health-system capacity, cultural beliefs, stigma and family roles when developing personalised care (15, 16).

To address this gap, there is a pressing need to evaluate adaptive interventions that vary in intensity and complexity to establish systematic approaches for individualised support across diverse survivorship trajectories. A culturally adapted intervention called Moving on After Breast Cancer Plus (Moving on ABC Plus) was developed and evaluated in a randomised controlled trial in Pakistan. The published protocol describes an intervention integrating a psychoeducation component called Moving on After Breast Cancer with culturally adapted cognitive behaviour therapy, comparing Moving on ABC Plus added to routine care with routine care alone, with a planned sample of 354 breast cancer patients with comorbid depression (22). The main results manuscript reports 96% retention at six-month follow-up and potential effectiveness for depression, anxiety, intrusive thoughts, self-esteem and health-related quality of life (23). Its effectiveness compared with less intensive psychosocial interventions, including low-intensity CBT approaches such as guided self-help, remains to be established. Culturally adapted CBT-based self-help has previously been evaluated for depression in Pakistan (24), but this does not establish its comparative effectiveness among breast cancer patients. In view of the varied symptom-management needs of survivors (25), robust, large-scale adaptive trials are needed to determine how interventions of differing intensity can be combined and sequenced in this context.

However, improving outcomes requires more than establishing clinical effectiveness. For an integrated approach to be adopted and sustained in resource-constrained settings, evidence is also needed on implementation and scale-up, economic consequences for patients and households, policy translation, and the research and clinical workforce required for delivery. At the population level, culturally appropriate awareness initiatives must be linked with reliable cancer surveillance to support early identification, service planning, monitoring, and evaluation. Accordingly, this programme combines an adaptive psychosocial intervention with implementation research, community and social media campaigns, evaluation of economic outcomes, sustained engagement with policymakers and stakeholders, capacity strengthening, and development of a standardised breast cancer registry.

### Aims and objectives

#### Aim

The overarching aim of this programme is to co-develop, generate and translate evidence on prevention, early identification, integrated psychosocial care and system-level capacity strengthening across the breast cancer pathways in Pakistan.

#### Objectives

1: Determine the clinical and cost-effectiveness of three adaptive treatment options, low-intensity guided self-help, Moving on ABC Plus, and Moving on ABC Plus with antidepressants, using a sequential, multiple assignment, randomised trial (SMART) in Pakistan (workstreams 1 and 4).

2: Co-develop and evaluate a context-sensitive implementation, scale-up and sustainability plan, informed by qualitative process evaluation, for embedding effective psychosocial interventions in routine practice (workstream 2).

3: Co-develop, implement and evaluate a culturally appropriate multimodal campaign to promote breast cancer awareness, early identification and timely help-seeking (workstream 3).

4: Engage policymakers and other stakeholders throughout the programme to strengthen research use, support policy implementation and promote sustainable adoption of effective approaches (workstream 5).

5: Strengthen research and clinical capacity and capability to support scalable and sustainable provision of integrated mental healthcare for women with breast cancer in Pakistan and partner countries (workstream 6).

6: Develop and pilot a standardised breast cancer registry, informed by World Health Organisation guidance, to strengthen surveillance and service planning in Sindh (workstream 7).

## Materials and Methods

### WS1: Clinical and cost-effectiveness of adaptive interventions for comorbid depression

An adaptive intervention involves a sequence of decision rules, defining whether, how, when and based on which measures, to alter the dosage (such as frequency or duration), type or delivery of treatment at decision stages while delivering care (26).

### Primary objective

To determine the clinical and cost-effectiveness of three adaptive interventions (low-intensity guided self-help, high-intensity Moving on ABC Plus, and Moving on ABC Plus with standard antidepressants) in improving depression remission rates compared with enhanced treatment as usual (E-TAU) at 48 weeks post-randomisation.

### Secondary objective

To determine the clinical and cost-effectiveness of three adaptive interventions (low-intensity guided self-help, high-intensity Moving on ABC Plus, and Moving on ABC Plus with antidepressants) in reducing anxiety and improving self-esteem, health-related quality of life and perceived social support compared with E-TAU.

### Design and setting

This is a sequential, multiple assignment, randomised trial (SMART) (26). The study will take place in community settings, primary care units, medical outpatient units, oncology clinics in public hospitals and charities across Karachi, Hyderabad, Nawabshah, Lahore, Faisalabad, Narowal, Rawalpindi, Islamabad, Multan, Peshawar, Gujranwala, Quetta and Abbottabad.

### Randomisation and masking

An independent off-site statistician will generate computer-based treatment allocations for randomisation (stage 1) and re-randomisation (stages 2 and 3). At stage 1, participants will be randomised to either low-intensity guided self-help or E-TAU. Remission on the Hamilton Rating Scale for Depression is defined as a score of 6 or less and will be used to distinguish responders from non-responders at stages 2 and 3. Responders at stages 2 and 3 will continue with monitoring and follow-up assessments until the end of the trial period, at week 48. Non-responders at stage 2 will be re-randomised to either twelve weeks of high-intensity Moving on ABC Plus or two weeks of an extended version of guided self-help. Non-responders at stage 3 will be re-randomised to either standard antidepressants added to two weeks of an extended version of Moving on ABC Plus, or two weeks of the extended version of Moving on ABC Plus alone. The central trial management team will communicate allocation to trial sites. At stages 2 and 3, assessors will be blinded to treatment allocation (Appendix 1 – Participants Flow).

### Participants

Women aged 18 years and above diagnosed with breast cancer (any stage) who have at least initiated treatment (i.e. surgery and/or radio or chemotherapy) for their breast cancer will be eligible to participate in the trial (including women on hormonal therapy post initial treatment)

All eligible women will be screened, after informed consent, for depression and those having 10 or more score on the Patient Health Questionnaire (PHQ-9) (27) will be invited for an interview to confirm the diagnosis of current major depressive episode (MDE) using the Structured Clinical Interview for DSM-5 Disorders, Research Version (SCID-5-RV) (28). Those meeting criteria of MDE, will be eligible to be enrolled into the trial.

Women lacking capacity to provide informed consent will be excluded such as those identified by clinicians with intellectual disability, dementia, experiencing severe medical and/or psychiatric illness requiring hospitalisation, or unable to engage in assessments/interventions. Women with stage 4 breast cancer with significant symptoms including metastatic lesions in lungs, liver and bones requiring daily treatments for symptomatic relief (e.g. daily use of 2 or more painkillers), restricting patient’s capacity to engage with assessments and / or interventions, will be excluded. Women currently receiving psychological therapy or taking antidepressant medications (e.g., SSRIs, SNRIs, or other prescribed antidepressants) will also be excluded from the study.

### Sample size

The sample size calculation is based on a sequential, multiple assignment, randomised trial (SMART), with depression remission measured using the Hamilton Rating Scale for Depression (HRSD ≤7) as the primary endpoint at 48 weeks after the three-stage adaptive interventions end. A total of 844 patients is required to achieve 90% power at a two-sided significance level of 0.05 to detect an effect size of 0.35, allowing for a 20% dropout rate and assuming an intraclass correlation (ICC) of 0.05. An ICC of 0.05 was used in a previous cluster randomised trial on depression among women in a conflict-affected setting in rural Swat, Pakistan (29). If 20 patients are recruited at each facility, 44 health facilities will be needed. Assuming 40% non-remitters at each phase, we will need to randomise 26,376, 13,188 and 844 participants in phases 1 to 3, respectively.

### Internal pilot

The internal pilot will assess the feasibility of achieving recruitment targets across all recruitment sites in the SMART trial. Progression to the full trial will depend on meeting the key objectives and stop/go criteria outlined below. The internal pilot phase will be informed by published work on recruitment progression rules (30). The key objectives are: i) To recruit a sufficient number of healthcare facilities and community settings to support the trial; and ii) To identify the proportion of eligible participants recruited across the trial recruitment centres and examine the feasibility of achieving recruitment targets for the full SMART trial.

The internal pilot success will be recruitment of 20% of 26376 = 5275 participants in the first 8 months of the recruitment period.

Stop-Go criteria:

1. GO if n = 4,748 (the Target minus 10%) or more participants are recruited into the trial during the first 8 months of the recruitment period.
2. Implement Rescue Plan if >60% (3165) but <90% (4747) participants recruited into the trial during the first 8 months of the recruitment period.
3. STOP if <60% (3165) participants recruited into study during the first 8 months of the recruitment period.

### Interventions

#### Intervention at stage 1 randomisation

Non-specialist-delivered low-intensity guided self-help (Khushi and Khatoon): This manualised intervention comprises 8 sessions and is further co-adapted for breast cancer survivors. The Khushi aur Khatoon manual has previously been used in a guided self-help trial among adolescents in Pakistan (31); that study does not establish its effectiveness in breast cancer survivors. The original manual focuses on stories of two characters with depression and anxiety (Khushi, meaning happiness, and Khatoon, meaning woman in Urdu), describing how they help themselves using CBT strategies. A clinical psychologist worked closely with the Community Engagement and Involvement group and the lead author of the manual to prioritise six interrelated sessions for stage 1 randomisation. The remaining two sessions (problem-solving and interpersonal relationships) will be delivered at stage 2 randomisation to non-responders only. Guided self-help is delivered by non-mental health specialists or facilitators, such as trained community health workers, recent psychology graduates, nurses and physiotherapists, either face-to-face or remotely. Facilitators will provide guidance on using the self-help book; each session will last 15–30 minutes. Standard protocols for training, competency assessment and supervision for both face-to-face and online intervention delivery are in place and will be reported in a separate trial protocol publication.

#### Intervention at stage 2 randomisation

Moving on After Breast Cancer Plus (Moving on ABC Plus) (22) is an integrated, high-intensity manualised intervention consisting of 12 sessions (45-60 minutes). The version of the manual used in this trial integrates two manuals already evaluated in a previous trial (22) and is delivered by project-based master’s-level psychologists. Moving on ABC Plus offers practical support and advice on life after breast cancer, managing difficulties, mindfulness, addressing fatigue, understanding the participant’s model of illness, improving personal effectiveness and social relationships (22). The sessions establish connections between mood, thoughts, activities and interpersonal relationships. Therapists also provide guidance on managing self-esteem using CBT techniques. A standard protocol for training, supervision and fidelity assessment is in place and will be reported in a separate trial protocol publication.

#### Intervention at stage 3 randomisation

Standardised pharmacological treatment (antidepressants) - The pharmacological treatment will be delivered by clinicians trained in the WHO mhGAP intervention for depression and trial-specific antidepressant prescribing. The training will be delivered by trained psychiatrists to these clinicians practising at recruiting sites.

The first line treatment for depression in breast cancer are SSRIs that have low interaction with the CYP2D6 such as citalopram/escitalopram, or sertraline (32, 33). Participants being initiated on an SSRI in the trial will be screened for concurrent medication use (drug interactions) thyroid function, vitamin B12, ECG findings and substance use if indicated, with monitoring and safe prescribing informed by the National Institute for Health and Care Excellence guideline (34). Participants will be counselled on potential side effects.

Participants will begin 30 weeks of sertraline treatment initiated at a daily dose of 25 mg for the first week. After that, flexible titration of sertraline will be permitted, by 50 mg increments every 1 to 2 weeks, as clinically indicated and tolerated, to a maximum daily dose of 200 mg. This will be guided by a predefined “Quick Anti-depressant chart” developed by the trial psychiatrists. Compliance with study treatment will be monitored by pill counts. The Morisky Medication-Taking Adherence Scale-MMAS (35) will be administered by the researcher to monitor adherence at each visit to the clinician. At every visit, patient feedback will be recorded through the Quick Inventory of Depressive Symptomatology (QIDS) (36) and Frequency, Intensity, and Burden of Side Effects Rating scale (FIBSER) (37). All clinicians / prescribers will receive monthly group supervision by the trial psychiatrists that will include case discussion. In case of onset of a severe psychiatric condition such as psychosis or a high risk of suicide, the clinicians will refer the participant to specialist mental health care based on a pre-defined referral pathway.

### Comparison group

#### Enhanced treatment as usual (E-TAU)

Participants in this arm will continue to follow their routine visits to healthcare facilities. All participants in the trial will be regularly monitored by trained research team and will be assessed for psychological well-being at weeks 6,18,30, and 48. In addition to psychological assessment at each follow-up, this will include information booklets based on a brief psychoeducational module to educate participants about the risks, symptoms, management, and referral support information for anxiety and depression.

### Primary outcome

The primary outcome will be depression remission at 48 weeks, measured using the Hamilton Rating Scale for Depression (HRSD) (38). A score of ≤7 is generally accepted to be within the normal range or to indicate clinical remission.

#### Secondary outcomes

These include reduced anxiety assessed using Generalized Anxiety Disorder – 7(39), improved self-esteem assessed using the Rosenberg Self-Esteem (RSE) Scale (40), perceived social support assessed using the Multidimensional Scale for Perceived Social Support (MSPSS) (41), and health-related quality of life assessed using EuroQol-5D (EQ-5D) (42) and Functional Assessment of Cancer Therapy - Breast (FACT-B) (43).

Outcomes will be assessed at baseline, weeks 6,18, 30, and 48 post-randomisation.

### Intervention fidelity and safety

Intervention providers will receive manual-based training, competency checks, regular supervision, and refresher training. We will record attendance, treatment received, protocol deviations, other care, and reasons for stopping treatment. Suicidal thoughts will be assessed at screening and follow-up, with urgent clinical review and referral when needed. Adverse events and suspected drug reactions will be recorded and reported to the sponsor, ethics committees, and Data Monitoring and Ethics Committee (DMEC). The DMEC will review safety and recruitment data and may recommend changes to, or early discontinuation of the trial.

### Statistical analysis

Descriptive statistics will be produced for outcome variables and for baseline characteristics of patients by treatment arm. Continuous variables will be summarised using number of observations, mean, median, standard deviation, minimum and maximum; categorical variables will be summarised by the number and percentage. Missing values in the baseline covariates will be imputed in covariate-adjusted analysis but will be excluded in subgroup analysis.

Study populations, imputation methods for dealing with missing baseline covariates and outcome variables, sensitivity analysis, covariate-adjusted analysis, and subgroup analysis, and shells of summary tables and figures from the statistical analyses described above will be detailed in the statistical analysis plan, which will be finalised and signed before the unblinding of the study.

The primary outcome will be analysed using a linear mixed model (LMM), allowing subjects to have an unequal number of observations, and accommodating missingness when the outcome is missing at random. Crude and adjusted treatment difference at each time point with 95% CI will be derived from LMM, and the corresponding effect size will also be estimated at each time point. Analysis of secondary continuous outcomes with repeated follow-up measurements will be performed in a similar way. In addition, binary outcome will be analysed using generalised linear mixed model (GLMM) and odds ratio between two groups at each time point will be derived. The primary analysis will be based on intention-to-treat, per-protocol analysis will also be performed as supportive analysis.

No interim analysis of outcomes is planned. No multiple adjustment will be made.

All statistical analyses will be performed using SAS 9.4 and Stata 16. Statistical analysis programmes will be developed, validated, and completed using a fake randomisation allocation sequence. Production of statistical analysis tables and figures based on the true treatment allocation will begin only after locking of the database and unblinding of the treatment allocation.

### Cost-effectiveness analysis

The Incremental Cost-Effectiveness Ratio (ICER) and Incremental Cost-Utility Ratio (ICUR) will be calculated to compare the costs and outcomes associated with the adaptive treatment regimes generated by the SMART design, rather than treating each randomisation stage as an independent economic evaluation. The primary economic evaluation will adopt both a health-system and societal perspective. The time horizon will be 48 weeks, corresponding to the trial follow-up period. The analysis will capture all relevant costs and outcomes accumulated over the treatment pathway, including costs associated with interventions received at each stage of the adaptive regime. Healthcare costs will include staffing, equipment, training, intervention delivery, and monitoring, as well as patient-level direct and indirect costs using bespoke tool (44). Resource use will be measured prospectively during the trial, using the Client Services Receipt Inventory (CSRI), and valued using appropriate Pakistan-specific unit costs and published/local sources, where available.

The benefits will be measured by the primary clinical outcome of depression remission based on HRSD scores and by health-related quality of life. Quality-adjusted life years (QALYs) (42) will be derived from EQ-5D assessments collected at baseline and follow-up time points, with utility values estimated using the appropriate value set and QALYs calculated using the area-under-the-curve approach over the 48-week trial period. The economic evaluation will account for the sequential nature of the SMART design and the re-randomisation of non-responders. Costs and outcomes will be accumulated across the treatment sequences experienced by participants, allowing comparisons of the relevant adaptive treatment regimes. Incremental costs and incremental effects will be estimated between the prespecified adaptive regimes, rather than comparing the interventions at individual stages in isolation.

Missing cost, resource-use and outcome data will be examined for the extent and pattern of missingness. Where appropriate, multiple imputation methods will be used to address missing data, with complete-case and other appropriate sensitivity analyses undertaken to assess the robustness of the findings (45). Uncertainty surrounding costs and outcomes will be explored using probabilistic sensitivity analysis (PSA), incorporating uncertainty in cost and outcome parameters, and results will be presented using cost-effectiveness acceptability curves (CEACs) (46). Deterministic sensitivity analyses will also be conducted for key assumptions, including alternative costing assumptions, treatment duration and valuation of resource use.

The cost-effectiveness results will be interpreted against a Pakistan-relevant willingness-to-pay (WTP) threshold for a unit of health gain. The analysis will consider available Pakistan-specific evidence on the opportunity cost and/or affordability of healthcare expenditure, including published country-level threshold estimates (47), and will explore a range of plausible WTP thresholds in sensitivity analyses. All costs will be expressed in constant Pakistani rupees, with appropriate adjustment for inflation where required. The final analysis and reporting will follow relevant CHEERS guidance (48) and appropriate health-economic methodological guidance (49).

### Process evaluation

The qualitative process evaluation will explore stakeholders’ experiences of delivering the proposed interventions and the contextual factors perceived to affect implementation, scale-up and sustainability, as well as the impact on those delivering and receiving the interventions over time.

One-to-one interviews will be conducted with:

● Facilitators of guided self-help intervention (n = 15 – 20 from across all 4 provinces, number is large as the intervention is delivered by a diverse cadre of non-specialists)

● Therapists of high-intensity Moving on ABC Plus intervention (n = 10 – 15 from across all four provinces, targeted number is less than guided self-help facilitators as the therapists will only be trained mental health specialists),
● Clinicians prescribing antidepressants for phase 3 of the trial (n = 6-8, clinicians will be with a narrowly defined clinical role),

● Participants who complete guided self-help intervention (n = 20-25)

● Participants who complete Moving on ABC Plus intervention (n = 15-20)

● Participants who complete antidepressant intervention (n = 10-15)

● Participants dropped out of any of the proposed interventions (n = 15-20)

● Family members of participants who received each intervention as mentioned above (n = 6-8)

● Healthcare professionals from recruiting healthcare centres from across four provinces (n = 8 – 10)

● Community engagers and influencers from each province of Pakistan (n = 8 −10)

● Policymakers (n = 8 – 10)

● Other stakeholders such as trainers of interventions and supervisors (n = 10 - 15)

The interviews will be guided by the semi-structured interview schedules in Urdu and other regional languages (such as Sindhi, Pashto, Balochi and Punjabi). These interview schedules will be developed by the trained qualitative researchers with experience of working with breast cancer survivors in Pakistan, in consultation with our Community Engagement and Involvement (CEI) groups of lived experience experts. The co-development of interview schedules will be informed through use of the Consolidated Framework of Implementation Research (CFIR) optimised for LMIC settings (50) and Normalisation Process Theory (NPT) (51)which will allow exploration of how the interventions become embedded and sustained (or not) in routine practice.

The qualitative dataset will be analysed using template analysis, with some codes and categories developed inductively (52) and some derived from NPT, CFIR and literature on scale-up and sustainability. Matrix analysis (53) will be used to make comparisons across different respondent groups, organisations and interventions. This first phase of analysis will lead to the development of analytical framework capturing key determinants and mechanisms of a successful scale-up process.

### WS2: Co-developing, evaluating and enabling implementation, scale-up and sustainability Aims

1. Co-develop and evaluate a set of context-sensitive implementation, scale-up and sustainability strategies to enable embedding of psychosocial interventions in routine practice at scale (WS2a–WS2c)
2. Use these evaluation findings, along with generic implementation science expertise, to inform work conducted as part of other workstreams (WS2d)

#### WS2a: Co-development of contextually sensitive implementation strategies

A meta-synthesis will be undertaken of existing datasets collected during previous process evaluations of the Moving on ABC Plus intervention. It will be informed by CFIR (50). Broadly, CFIR components include perceptions of the intervention itself, the local setting in which interventions will be delivered, the wider context, people delivering and receiving the interventions, and the implementation process. Mapping existing data to CFIR components will help identify key facilitators, lessons learned and barriers to implementation in the proposed workstream 1 study sites and inform subsequent WS2 activities. A one-day mixed-stakeholder workshop (n=35) will be organised to co-develop and prioritise contextually sensitive implementation strategies. Participants will work in smaller groups (6–8) to identify strategies to address the challenges identified. These will be compiled across groups, and attendees will take part in a two-phase electronic voting exercise to prioritise strategies. After the initial vote, the top three strategies will be assessed against the APEASE (Acceptability, Practicability, Effectiveness, Affordability, Spill-over effects, and Equity) criteria (54) before a second vote finalises the features and configurations of implementation strategies. We will work with our PPIE panel and local stakeholders to refine these strategies after the workshop to ensure their contextual and cultural sensitivity.

#### WS2b: Comparative process evaluation embedded within the WS1 RCT

The co-produced configurations of implementation strategies developed in WS2a (likely to include training (55), external facilitation (56), opinion leaders (57) and educational materials (58) will be evaluated through a qualitative comparative evaluation with a supplementary quantitative component. This is described in the process evaluation section for the WS1 SMART trial.

#### WS2c: Synthesis of data to develop a framework guiding sustainable adoption at scale

We will synthesise the insights gained from WS2a and WS2b using the CFIR and NPT to determine the ‘core enabling ingredients’ necessary to achieve sustained adoption, as well as ‘adjustable elements’ that would vary across different implementation contexts. This blueprint will describe core barriers and enablers encountered, any variability in uptake that influences outcomes, any capacity for local adaptation, and the costs/resources necessary to embed and sustain the intervention in practice.

#### WS2d: Providing implementation science support across the research programme

The research team for this workstream will provide implementation science support to all other workstreams (particularly WS3, WS5 and WS6) to ensure that real-world implementation is informed by theory and evidence and fits service needs and contexts. This will enhance understanding and use of the evidence, theory and methods needed to underpin an implementation-literate health and care system.

### WS3: Multimodal campaign for prevention and early identification of breast cancer

Late detection of breast cancer is a major cause of high cancer mortality rates. Common reasons include limited awareness of breast cancer symptoms (2), denial, negative perceptions of the disease, over-reliance on traditional medicine, misperceived risk, emotional barriers and negative perceptions of screening (2). Media and communication campaigns offer one way to raise awareness, promote early detection and improve treatment outcomes globally (8–10, 13). WS3 will co-develop, implement and evaluate a culturally sensitive, multimodal breast cancer awareness campaign in Pakistan, combining social media with community-facing channels to avoid excluding women with limited digital access. The proposed campaign will be grounded in the COM-B framework and the Theoretical Domains Framework (TDF) (59, 60). COM-B proposes that three core components interact to influence behaviour: capability, opportunity and motivation. Capability is an individual’s psychological and physical capacity to engage in the desired behaviour. Opportunity comprises external social and physical factors that enable or hinder the behaviour. Motivation comprises reflective and automatic processes that drive behaviour (59). TDF is an implementation science and behaviour change framework that supports identification of individual barriers and facilitators to change (60). It expands on the three COM-B categories. The 14 TDF factors grouped into COM-B categories are: capability (1-knowledge, 2-skills, 3-memory, attention and decision processes, 4-habits); opportunity (6-environmental context/resources, 7-social influences); and motivation (7-beliefs about capabilities, 8-social/professional role/identity, 9-beliefs about consequences, 10-emotions, 11-goals, 12-intentions, 13-reinforcing behaviour, 14-optimism/pessimism) (60).

### WS3 aims to

Co-design a comprehensive, culturally appropriate, multimodal breast cancer awareness campaign with breast cancer survivors, caregivers, healthcare professionals, Community Engagement and Involvement (CEI) members and community influencers.

1. To identify and analyse cultural, social, emotional, practical and health-system barriers and enablers related to breast self-examination, timely help-seeking for breast concerns, and informed uptake of mammography in Pakistan, using COM-B/TDF-informed analysis.
2. To develop, user-test and refine culturally appropriate campaign messages and materials that address misconceptions, myths, stigma and taboos, and promote regular breast self-examination, timely help-seeking for breast concerns and informed uptake of mammography.
3. To evaluate pre-post changes in behavioural intentions, self-reported behaviours, knowledge, attitudes, practices, COM-B constructs, health information-seeking and psychosocial outcomes following campaign dissemination.
4. To evaluate campaign process and message outcomes, including reach, engagement, exposure, recall, acceptability, relevance, trust/credibility and psychological reactance, and explore whether the campaign supports improved patient-physician and family communication about breast cancer awareness, diagnosis, treatment and living with illness.

### Health communication campaign design and implementation

We will use a mixed-methods design, combining quantitative and qualitative approaches, to understand the impact of the social media campaign and explore participants’ experiences and perceptions. Eligible individuals will be breast cancer survivors, caregivers and healthcare professionals aged 18–65 years who actively use social media and reside in the target regions. Where feasible, community participants with limited or no social media access will also be consulted through CEI groups and community organisations to strengthen equity and reach.

The workstream will be commenced in three phases. During phase 1, a baseline survey will be conducted with breast cancer survivors and caregivers (n=600). Breast cancer survivors will complete Breast Cancer Stigma Assessment Scale (61) to report stigma they experienced, Functional Assessment of Cancer Therapy – Breast (FACT-B) scale (43) to measure quality of life, the Improved Stress-Scale for Women with Newly Diagnosed Breast Cancer (62) to assess stress levels in recently diagnosed breast cancer survivors, the Young Women with Breast Cancer Inventory (YWBCI) (63) to assess the subjective experiences of young women diagnosed with breast cancer, the Cancer Patient Optimism Scale (CPOS) (64) to measure belief in the appropriateness of their treatment decisions and their hopefulness about treatment outcomes and the Cancer Behavioural Inventory-Brief (65) to assess level of coping self-efficacy. Moreover, behaviours and behavioural intentions in last month will be recorded through structured questions. The caregivers will complete the Caregiver Strain Index (CSI) (66), and the Cancer Awareness Measure (CAM) (67) to assess awareness and knowledge of cancer-related topics.

During phase 2, a comprehensive qualitative assessment will be conducted with a purposive subset of phase 1 participants, healthcare professionals, and community influencers (approximately n=100) to explore barriers and enablers related to three key behaviours: breast self-awareness, timely help-seeking, and access to clinical assessment when women have concerns. In-depth interviews and focus group discussions will include breast cancer survivors, healthcare professionals, family members or friends, and other community stakeholders. Sampling will seek diversity in age, location, digital access, and prior experience of breast cancer services.

This phase also incorporates photovoice methodology that allows participants to use photography to document and share their perspectives on breast cancer lived experiences. This visual approach will inform the campaign features and messages by exploring personal and emotive expressions and facilitating storytelling among patients, physicians, and caregivers. Informed consent, safeguarding and anonymity procedures will be used for any image, story or quote intended for public-facing communication. The photovoice process will be carried out in parallel to the qualitative phase.

During phase 3, insights from consultation meetings, qualitative assessments, photovoice outputs and baseline data will inform campaign messages tailored to the target audience. Campaign co-design will draw on experience-based co-design (EBCD) (68), analysis of behavioural influences from earlier phases (59) and TDF (69). The main objectives are to engage viewers with three core themes: (1) breast cancer prevention; (2) identifying early signs and symptoms; and (3) understanding appropriate screening and clinical assessment while addressing stigma associated with breast cancer screening. Using the Theory and Techniques Tool (70), we will select candidate behaviour change techniques that align with the behavioural influences identified earlier and are feasible and appropriate for campaign delivery during the co-design workshops. Campaign materials will use plain language in local languages, survivor-informed messaging, visual content, short videos, WhatsApp-shareable assets and signposting to appropriate services where feasible. Once the content and materials are finalised, the aforementioned subset of participants will be invited to user-testing workshops to provide feedback on relevance, cultural appropriateness, accuracy, accessibility and effectiveness. Iterative feedback will inform refinement of the campaign content and materials.

Following campaign implementation, evaluation will use qualitative and quantitative methods. Pre- and post-campaign quantitative data will be compared to assess changes in knowledge, attitudes, practices and psychosocial variables. Behavioural intention (i.e. motivation to perform regular self-examination and seek information) will be the primary outcome. Secondary outcomes include self-stigma (71), campaign reach and perceived general self-efficacy assessed using the Generalized Self-Efficacy Scale (72). Additional measures include psychological reactance to health messages, reach and engagement metrics, message exposure and recall, sentiment analysis, and message source trust and credibility. Semi-structured interviews will explore participants’ experiences, perceptions and insights regarding the campaign, its effectiveness, and its influence on their capabilities, opportunities and motivations related to breast cancer prevention. Focus group discussions will explore group perspectives on the campaign’s impact, changes in awareness and behavioural intentions.

### Analysis

Quantitative and qualitative findings will be triangulated to identify converging or diverging insights, providing a more comprehensive understanding of the campaign’s effectiveness. For the population-based pre- and post-intervention design, multiple linear regression analysis will be conducted in R version 3.6.1 (73) and SAS 9.4 to examine participants’ characteristics and changes in behavioural intention, capabilities, opportunities and motivations regarding breast cancer prevention. Framework analysis will be used to analyse qualitative data from co-design workshops and focus group discussions with stakeholders and participants. Each social platform’s analytics dashboard will provide key metrics, including likes, comments, shares and emojis. Comments will undergo thematic analysis to explore narratives, stories and lived experiences. A light-touch moderation and misinformation response process will be built into campaign delivery.

### WS4: Estimating impact of mental health conditions on economic outcomes

In addition to the cost-effectiveness analysis (WS1), the study will examine the effects of randomised treatment assignment on economic outcomes among breast cancer patients and explore associations between changes in depression symptoms and economic outcomes. The causal analysis will be based on randomised treatment assignments within the SMART design. Analyses involving depression severity or remission will be considered exploratory associations and will not be interpreted as causal effects.

At each phase of randomisation under the SMART design (WS1), respondents will report key economic variables, including employment status, income, working hours, and hourly wages, along with demographics at baseline (education, occupation, and region of residence). Data from hospital and patient will be used, where available, to assess changes in economic outcomes over the study period. Economic outcomes will be analysed separately according to their measurement scale and distribution rather than being combined into a single outcome. Household income, wages, and working hours will generally be treated as continuous outcomes, while employment status will be analysed as a binary or categorical outcome, as appropriate.

For the causal analysis, the effect of randomised treatment assignment on each economic outcome will be estimated separately. In phase 1, treatment assignment to guided self-help versus enhanced treatment as usual (E-TAU) will be used as the explanatory variable. In phases 2 and 3, the relevant randomised treatment assignments among eligible non-responders will be used as explanatory variables. The analysis will account for the sequential randomisation and adaptive structure of the SMART design.

For a continuous economic outcome, the following model will be used:

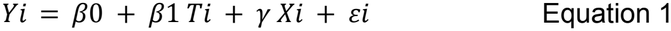

where (Y_i_) represents the specific economic outcome for participant (i), such as change in household income, wages, or working hours; (T_i_) represents the randomised treatment assignment at the relevant stage of the SMART design; (X_i_) represents prespecified baseline covariates; *β*1represents the estimated effect of randomised treatment assignment on the specified economic outcome; and *εi* represents the error term. Continuous economic outcomes will be analysed using linear regression where appropriate, or an appropriate generalised linear model where the distribution of the outcome does not support standard linear regression. Employment status will be analysed using logistic regression where binary, and multinomial logistic regression where more than two employment categories are relevant. Count outcomes, if identified, will be analysed using appropriate count regression models.

Separately, exploratory analyses will examine the association between depression symptoms and economic outcomes. Change in HRSD score will be modelled as a continuous explanatory variable, while depression remission (HRSD ≤7) will be examined as a binary explanatory variable in separate models. For continuous economic outcomes, the exploratory association between change in depression symptoms and economic outcomes will be estimated using:

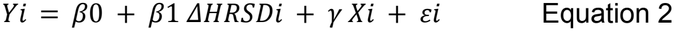

where (Y_i_) represents the specific economic outcome for participant (i); *ΔHRSDi* represents the change in HRSD score from baseline to the relevant follow-up; (X_i_) represents prespecified baseline covariates; and *β*1 represents the estimated association between change in depression symptoms and the specified economic outcome.

A separate model will examine the association between depression remission and economic outcomes:

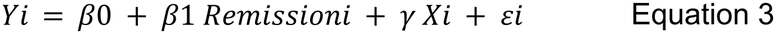

where (Remission_i_ = 1) if the participant has an HRSD score ≤7 and (Remission_i_ = 0) otherwise. These analyses will be interpreted as exploratory associations and not as estimates of the causal effect of depression on economic outcomes, because depression status and changes in depression are not randomly assigned and may be influenced by treatment, baseline characteristics, and other factors.

The choice of regression model for each economic outcome will be prespecified according to the measurement scale and distribution of the outcome. Model assumptions will be assessed using appropriate diagnostic procedures, and transformations or alternative model specifications will be considered where required. Missing economic and outcome data will be examined for their extent and pattern and, where appropriate, addressed using multiple imputation, with sensitivity analyses undertaken to assess the robustness of findings.

### WS5: Engagement with policymakers and parliamentarians

This WS will work in collaboration with health and academia, social enterprises, government (Ministry of Health) and non-government sectors, health system managers (hospital administrations), voluntary organisations, and the community to co-produce knowledge for prevention and management of breast cancer and depression.

### Objectives

● Strengthen partnerships between policymakers and researchers to co-produce research.
● Assess current capacity of policymakers using culturally appropriate and validated measure SEER (Seeking, Engaging with, and Evaluating Research) developed for policymakers (74).
● Educating/informing policymakers on how to utilise research and develop evidence-based health systems.
● Meet with policymakers at least twice a year to share ongoing work and findings. Ensure sustainability of integrated psychosocial care plan and multimodal social media campaign.

Through this workstream, the research team intends to have an impact on Pakistan’s ongoing efforts to improve and execute mental health policies as part of our overall strategy. This is being done by fostering a working relationship with the Health Services Academy, and the Ministry of Health, Sindh. Pakistan Institute of Living and Learning (PILL), the Sponsor, is also collaborating with the leaders of Pakistan’s federal and provincial legislatures on Sustainable Development Goals (SDGs). The established platform will serve as an excellent opportunity to engage with policymakers and parliamentarians to share the findings and evidence-based service development.

### Evaluation

We will assess engagement with policymakers and stakeholders from government, health services, academia, civil society, and communities. Attendance records, the SEER measure, and interviews at baseline and follow-up will assess research use, policy influence, decisions, commitments, and follow-up actions. Quantitative and qualitative findings will be combined to examine how the programme contributes to policy and service change.

### WS6: Capacity building in research and clinical practice Objectives

● To mobilise knowledge in innovative trial design for global mental health research.
● To fund and supervise 6 PhD and 10 MPhil studentships.
● To deliver an accessible and targeted programme of research methods training for at least 500 early-career researchers, particularly those working in oncology and mental health-related fields.
● To introduce a formal, accredited certificate programme in research methods for 50 students from year 2 onwards, and a diploma programme for 20 students.
● To develop, deliver, and evaluate a programme of training for psychosocial interventions and integrated care planning.
● To develop and deliver psychosocial intervention training and supervision for therapists and supervisors in workstream 1 (SMART trial).
● To develop and deliver training for community health workers, nurses, and general practitioners in the assessment and early detection of breast cancer

### Building research and methodological capacity

***Knowledge mobilisation for innovative trial design in global mental health –*** An annual one-day event will be hosted throughout the programme’s life to build capacity and share learning on Innovative Trial Design in Global Health. The event will involve plenary talks from key international speakers, methods workshops, and abstract submissions for short talks and poster presentation will also be invited to showcase innovative trial designs in global health.

***Fully funded 6 PhD and 10 MPhil studentships -*** Students will be registered full-time for 3 years (PhD) or 2 years (MPhil) with a local university. Supervision will be provided by expert multidisciplinary teams of senior academics from both local and UK universities.

***Introduction of an accredited certificate and diploma programme in research methods -*** a postgraduate certificate programme (n=50 students per year starting from year 2) and an associated postgraduate diploma programme (n=20 students per year starting from year 3) will be delivered during the programme. Students from medical, nursing, and mental health backgrounds will be enrolled on this programme.

***Accessible programme of research and methods training and support -*** training modules for evidence synthesis, RCTs, innovative trial design, health economics, qualitative research in healthcare, and evaluating and implementing complex interventions will be delivered to at least 500 early-career researchers across proposed workshops (at least 100 per year of the programme).

### Increasing capacity in psychosocial interventions and integrated care planning

***Programme of training for psychosocial interventions and integrated care planning -*** Specific training packages will be developed and delivered to support SMART trial therapists delivering low-intensity guided self-help or high-intensity Moving on ABC Plus. A total of 100 master’s-level psychologists from participating trial sites will be appointed and trained in Moving on ABC Plus. This training will also be offered to psychologists graduating from partner universities across Pakistan (250 psychologists per year from year 2; n=1000). A total of 50 psychology graduates will be offered a diploma in CBT each year from year 2. In addition, 200 community health workers will be appointed and trained to deliver guided self-help. A further 4000 healthcare and community workers across Pakistan will receive low-intensity guided self-help training through a train-the-trainer approach to increase reach and support sustainability beyond the funded programme.

***Training for community health workers, nurses, and general practitioners in the assessment and early detection of breast cancer*** *-* The early detection and assessment of breast cancer is vital to improving outcomes for women. This programme also aims to develop a train-the-trainer package for community and primary health workers in prevention, early detection, and assessment of breast cancer.

### Evaluation

We will assess participation, completion, satisfaction, knowledge, skills, use in practice, research outputs, and sustainability. Data will be collected at baseline and follow-up using attendance records, surveys, competency assessments, and interviews. The findings will be used to improve the training and supervision.

### WS7: Establishing a breast cancer registry Objectives

● To develop a standard breast cancer registry using the template proposed by the World Health Organisation for standardised cancer registries.
● To embed the WHO cancer registry variables into already existing cancer registries in Pakistan
● To pilot test standardised breast cancer registry across the province of Sindh.

This study will adopt a mixed-methods approach, incorporating both qualitative and quantitative methods to develop and pilot test BCR in Sindh, Pakistan. The study will be conducted in two phases:

1. Development of the BCR
2. Pilot testing of BCR

The development of BCR will involve a consultative process engaging multiple stakeholders, including oncologists, breast surgeons, pathologists, epidemiologists, data scientists, and public health experts. The registry will follow the WHO Global Cancer Registry model. The RAND/UCLA Appropriateness Method (74) will be used to systematically achieve expert consensus on the variables to be included in the breast cancer registry. This method combines the best available evidence with expert judgement through a structured, iterative rating process. This will help to identify a set of core variables that are clinically relevant, feasible to collect within the local healthcare context in Sindh, and essential for informing patient care, research, and policy. The process will involve (i) development of candidate variable list, (ii) expert panel selection, (iii) Round 1 independent rating and its analysis (iv) round 2 consensus meeting and re-rating, and (v) final classification of variables.

The pilot testing of BCR during phase 2 will be carried out at the Diagnostic and Research Laboratory (DRL), Hyderabad, under the Liaquat University of Medical & Health Sciences (LUMHS), Jamshoro, Pakistan. This laboratory serves as a regional diagnostic and academic centre catering to millions across interior Sindh. In response to the growing cancer burden and the absence of reliable data from the region, DRL launched the Hyderabad Cancer Registry as an institutional initiative to document, analyse, and monitor malignancy trends in central and southern Sindh. The HCR platform will be used to incorporate the BCR into existing system. Training materials will include screenshots of registry navigation, a data dictionary and instructions for using ancillary registry features. A 3-hour training session will include hands-on practice with the software. Data will be entered prospectively for patients referred to the participating HCR healthcare facility over a 6-month period following launch. Data collectors will also record registry feasibility indicators in an Excel file, such as the time taken to enter data.

During pilot testing, semi-structured interviews will be conducted with healthcare staff (approximately n=8–10), all data collectors, and patients and family members (up to n=15). Participants will be purposively sampled to capture different roles and experiences. Interviews will explore acceptability, feasibility, workload, data quality, confidentiality, interoperability, and requirements for scale-up. With consent, interviews will be audio-recorded, transcribed, and analysed using framework analysis. Registry metrics and qualitative findings will be integrated to refine the system and determine readiness for wider implementation.

### Study Status and Timeline

Participant recruitment is currently ongoing and expected to be completed by January 2028. Data collection, including outcome assessments and process evaluation activities, is anticipated to conclude by February 2029. Study results are expected to be available by May 2029.

### Patient and Public Involvement / Community Engagement and Involvement

Community Engagement and Involvement (CEI) and Patient and Public Involvement (PPI) are embedded across the Moving on ABC programme to ensure that intervention components, communication materials and participant-facing documents reflect the lived experiences and cultural realities of breast cancer survivors in Pakistan.

We established four Community Engagement and Involvement (CEI) groups during the preparatory phase, each comprising 6 −10 breast cancer survivors from each province of Pakistan. These groups include voices from marginalised populations – such as refugees, migrants, women from low socio-economic backgrounds, those with limited education, and rural residents. The CEI members will continue to contribute actively across the programme, including qualitative data collection and analysis, recruitment and retention strategies, social media campaigns, policy consultations, and capacity-building activities.

The CEI groups are composed entirely of breast cancer survivors and caregivers, representing diverse social and clinical backgrounds. CEI engagement occurs through structured group discussions, virtual meetings, in-person sessions, and ongoing WhatsApp-based consultation. This enables consistent participation despite health, distance, or caregiving responsibilities. Individual CEI members have expressed willingness to support survivor recruitment for the trial and have provided insights into the participant experience, helping the research team understand barriers to participation and opportunities to enhance engagement. The CEI group will continue to support i) refinement of lay summaries, ii) survivor-informed messaging, iii) public awareness materials, iv) culturally appropriate dissemination strategies. Ongoing consultation with CEI members will help ensure that trial output remains accessible and reflective of survivor priorities. We will provide tailored training in qualitative research methods for women with lived experience. Training will be offered to contributors to strengthen their role in research and dissemination.

Building on partnerships with non-profit organisations we will extend reach into remote and underserved areas, ensuring that vulnerable populations remain central to programme delivery and impact.

### Ethics, registration, data management, and dissemination

Each workstream involving human participants will obtain approval from the relevant institutional and national research ethics committees before recruitment. Written informed consent will be obtained in the participant’s preferred language; separate consent will cover audio-recording, photography, quotation, and data linkage where applicable. The SMART trial will be prospectively registered before enrolment, and the protocol, statistical analysis plan, and health economic analysis plan will be version controlled. Data will be entered into secure, access-controlled systems, with validation checks, audit trails, regular backups, and procedures for confidentiality, retention, and approved sharing of de-identified data. Protocol amendments will be approved and communicated to investigators, oversight committees, registries, and ethics bodies. Findings will be disseminated through peer-reviewed publications, policy briefings, community events, accessible summaries, and stakeholder networks, irrespective of the direction of results.

## CONCLUSION

This research programme brings together rigorous evaluation of culturally relevant, adaptive psychological interventions through the SMART trial, implementation science, cost-effectiveness analysis, co-development of a multimodal awareness campaign for prevention and early identification of breast cancer, and piloting of a provincial breast cancer registry. Meaningful Community Engagement and Involvement is central to this approach, with provincial groups shaping programme design, delivery and dissemination to enhance cultural relevance and equity. Opportunities to strengthen clinical and research capacity and capability aim to strengthen local research and service delivery systems.

## Data Availability

No datasets were generated or analysed during the current study. All relevant data from this study will be made available upon study completion.

## ACKNOWLEDGEMENTS

Moving on ABC Programme Collaboration

Adnan A. Jabbar — Professor and Chair, Department of Oncology, Dr Ziauddin Hospital —

Ahmad Ijaz Masood — Oncologist, Fatima Medical Centre, Rasheed Abad, Multan —

Ali Razaque — Chief Executive Officer, Punjab Health Initiative Management Company, Lahore —

Aliya Shaima — General and Laparoscopic Surgeon specialising in breast and perianal surgery, Allied Hospital Faisalabad —

Amira Shami — Institute of Nuclear Medicine and Oncology Lahore, Lahore —

Amjad Ali — Breast Surgeon, Life Care Hospital, Peshawar —

Ayesha Isani — Pakistan Institute of Medical Sciences, Rawalpindi —

Ghulam Haider — Professor of Oncology and Head, Department of Oncology, Jinnah Postgraduate Medical Centre

Hayat Sasoli — Assistant Professor and Consultant Medical Oncologist, Bolan Medical Complex, Quetta —

Irum Sabir Ali — Khyber Teaching Hospital, Peshawar —

Rao Atiq Anwar Khan — Head, Nishtar Cancer Centre, Multan

## ETHICS STATEMENT

Ethical approval for the study was obtained from the National Bioethics Committee of Pakistan (approval no. 4-87/NBCR-1246/24-25/2023). Written informed consent will be obtained from all participants prior to participation in the study.

## REFERENCES

1. Bray F, Ferlay J, Soerjomataram I, Siegel RL, Torre LA, Jemal A. Global cancer statistics 2018: GLOBOCAN estimates of incidence and mortality worldwide for 36 cancers in 185 countries. CA: a cancer journal for clinicians. 2018;68(6):394–424.

2. Rivera-Franco MM, Leon-Rodriguez E. Delays in breast cancer detection and treatment in developing countries. Breast cancer: basic and clinical research. 2018;12:1178223417752677.

3. Petrova D, Garrido D, Špacírová Z, Fernández-Martínez NF, Ivanova G, Rodríguez-Barranco M, et al. Duration of the patient interval in breast cancer and factors associated with longer delays in low-and middle-income countries: A systematic review with meta-analysis. Psycho-Oncology. 2023;32(1):13–24.

4. Basra MAR, Saher M, Athar MM, Raza MH. Breast cancer in Pakistan a critical appraisal of the situation regarding female health and where the nation stands. Asian Pacific Journal of Cancer Prevention. 2016;17(7):3035–41.

5. Pilevarzadeh M, Amirshahi M, Afsargharehbagh R, Rafiemanesh H, Hashemi S-M, Balouchi A. Global prevalence of depression among breast cancer patients: a systematic review and meta-analysis. Breast cancer research and treatment. 2019;176(3):519–33.

6. Tarı Selçuk K, Avcı D, Yılmaz Dündar G, Mercan Y, editors. Breast cancer screening behaviors in women aged 40 years and over in a semi-urban region in Turkey: relationships with health beliefs. Healthcare; 2020: Mdpi.

7. Htay MNN, Dahlui M, Schliemann D, Cardwell CR, Loh SY, Ibrahim Tamin NSB, et al. Changing health beliefs about breast cancer screening among women in multi-ethnic Malaysia. International Journal of Environmental Research and Public Health. 2022;19(3):1618.

8. Schliemann D, Htay MNN, Dahlui M, Paramasivam D, Cardwell CR, Ibrahim Tamin NSB, et al. Impact of a mass media campaign on breast cancer symptoms awareness and screening uptake in Malaysia: findings from a quasi-experimental study. BMJ open. 2020;10(8):e036503.

9. Croager EJ, Gray V, Pratt IS, Slevin T, Pettigrew S, Holman CDa, et al. Find Cancer Early: evaluation of a community education campaign to increase awareness of cancer signs and symptoms in people in regional Western Australians. Frontiers in public health. 2018;6:22.

10. Mazari FAK, Holt S, Azmy IA. The impact of “Be Clear on Cancer” campaign on breast care services provided by a specialist oncoplastic unit–A retrospective case control study. International Journal of Surgery. 2017;47:54–60.

11. Basch CH, Hillyer GC, Yalamanchili B, Morris A. How TikTok is being used to help individuals cope with breast cancer: cross-sectional content analysis. JMIR cancer. 2022;8(4):e42245.

12. Mikal JP, Beckstrand MJ, Parks E, Oyenuga M, Odebunmi T, Okedele O, et al. Online social support among breast cancer patients: longitudinal changes to Facebook use following breast cancer diagnosis and transition off therapy. Journal of Cancer Survivorship. 2020;14(3):322–30.

13. Plackett R, Kaushal A, Kassianos AP, Cross A, Lewins D, Sheringham J, et al. Use of social media to promote cancer screening and early diagnosis: scoping review. Journal of medical Internet research. 2020;22(11):e21582.

14. Anderson BO, Ilbawi AM, Fidarova E, Weiderpass E, Stevens L, Abdel-Wahab M, et al. The Global Breast Cancer Initiative: a strategic collaboration to strengthen health care for non-communicable diseases. The Lancet Oncology. 2021;22(5):578–81.

15. Bergerot CD, Dizon DS, Ilbawi AM, Anderson BO. Global breast cancer initiative: A platform to address the psycho-oncology of cancer in low-and middle-income countries for improving global breast cancer outcomes. Wiley Online Library; 2023. p. 6–9.

16. Hashemi S-M, Rafiemanesh H, Aghamohammadi T, Badakhsh M, Amirshahi M, Sari M, et al. Prevalence of anxiety among breast cancer patients: a systematic review and meta-analysis. Breast Cancer. 2020;27(2):166–78.

17. Wang X, Wang N, Zhong L, Wang S, Zheng Y, Yang B, et al. Prognostic value of depression and anxiety on breast cancer recurrence and mortality: a systematic review and meta-analysis of 282,203 patients. Molecular psychiatry. 2020;25(12):3186–97.

18. Bergerot C, Jacobsen PB, Rosa WE, Lam WWT, Dunn J, Fernández-González L, et al. Global unmet psychosocial needs in cancer care: health policy. EClinicalMedicine. 2024;78.

19. Olsson Möller U, Beck I, Rydén L, Malmström M. A comprehensive approach to rehabilitation interventions following breast cancer treatment-a systematic review of systematic reviews. BMC cancer. 2019;19(1):472.

20. Ye M, Du K, Zhou J, Zhou Q, Shou M, Hu B, et al. A meta-analysis of the efficacy of cognitive behavior therapy on quality of life and psychological health of breast cancer survivors and patients. Psycho-oncology. 2018;27(7):1695–703.

21. Guarino A, Polini C, Forte G, Favieri F, Boncompagni I, Casagrande M. The effectiveness of psychological treatments in women with breast cancer: A systematic review and meta-analysis. Journal of clinical medicine. 2020;9(1):209.

22. Husain N, Kiran T, Chaudhry IB, Sultan S, Dawood S, Lunat F, et al. Integrated Moving on After Breast Cancer and Culturally Adapted Cognitive Behavior Therapy intervention for depression and anxiety among Pakistani women with breast cancer: Protocol of a randomized controlled trial. SAGE Open Medicine. 2023;11:20503121231177549.

23. Kiran, et al. Integrated Moving on After Breast Cancer and Culturally Adapted Cognitive Behavior Therapy intervention for depression and anxiety among Pakistani women with breast cancer: A randomized controlled trial. Manuscript in preparation. 2026.

24. Naeem F, Sarhandi I, Gul M, Khalid M, Aslam M, Anbrin A, et al. A multicentre randomised controlled trial of a carer supervised culturally adapted CBT (CaCBT) based self-help for depression in Pakistan. Journal of affective disorders. 2014;156:224–7.

25. Li M-Y, Yao L-Q, Liu X-L, Tan J-YB, Wang T. Effects of nonpharmacological interventions on symptom clusters in breast cancer survivors: A systematic review of randomized controlled trials. Asia-Pacific Journal of Oncology Nursing. 2024;11(3):100380.

26. Artman WJ, Nahum-Shani I, Wu T, Mckay JR, Ertefaie A. Power analysis in a SMART design: sample size estimation for determining the best embedded dynamic treatment regime. Biostatistics. 2020;21(3):432–48.

27. Kroenke K, Spitzer RL, Williams JB. Patient health questionnaire-9. Journal of Psychosomatic Research. 1999.

28. First MB, Williams JB, Karg RS, Spitzer RL. Structured clinical interview for DSM-5 disorders. Clinician Version (SCID-5-CV). 2015;2015.

29. Rahman A, Khan MN, Hamdani SU, Chiumento A, Akhtar P, Nazir H, et al. Effectiveness of a brief group psychological intervention for women in a post-conflict setting in Pakistan: a single-blind, cluster, randomised controlled trial. The Lancet. 2019;393(10182):1733–44.

30. Hampson L, Williamson P, Wilby M, Jaki T. Recruitment progression rules for internal pilot studies monitoring recruitment. Trials. 2015;16(Suppl 2):O89.

31. Amin R, Iqbal A, Naeem F, Irfan M. Effectiveness of a culturally adapted cognitive behavioural therapy-based guided self-help (CACBT-GSH) intervention to reduce social anxiety and enhance self-esteem in adolescents: a randomized controlled trial from Pakistan. Behavioural and cognitive psychotherapy. 2020;48(5):503–14.

32. Li M, Kennedy EB, Byrne N, Gérin-Lajoie C, Katz MR, Keshavarz H, et al. Management of depression in patients with cancer: a clinical practice guideline. Journal of oncology practice. 2016;12(8):747–56.

33. Andersen BL, Lacchetti C, Ashing K, Berek JS, Berman BS, Bolte S, et al. Management of anxiety and depression in adult survivors of cancer: ASCO guideline update. Journal of Clinical Oncology. 2023;41(18):3426–53.

34. NIHR. Depression in adults: Treatment and management (NICE Guideline No. NG222). 2022.

35. Morisky DE, Green LW, Levine DM. Concurrent and predictive validity of a self-reported measure of medication adherence. Medical care. 1986;24(1):67–74.

36. Rush AJ, Trivedi MH, Ibrahim HM, Carmody TJ, Arnow B, Klein DN, et al. The 16-Item Quick Inventory of Depressive Symptomatology (QIDS), clinician rating (QIDS-C), and self-report (QIDS-SR): a psychometric evaluation in patients with chronic major depression. Biological psychiatry. 2003;54(5):573–83.

37. Wisniewski SR, Rush AJ, Balasubramani G, Trivedi MH, Nierenberg AA, Investigators SD. Self-rated global measure of the frequency, intensity, and burden of side effects. Journal of Psychiatric Practice®. 2006;12(2):71–9.

38. Hamilton M. Development of a rating scale for primary depressive illness. British journal of social and clinical psychology. 1967;6(4):278–96.

39. Spitzer RL, Kroenke K, Williams JB, Löwe B. A brief measure for assessing generalized anxiety disorder: the GAD-7. Archives of internal medicine. 2006;166(10):1092–7.

40. Rosenberg M. Rosenberg self-esteem scale (RSE). Acceptance and commitment therapy Measures package. 1965;61(52):18.

41. Zimet GD, Dahlem NW, Zimet SG, Farley GK. The multidimensional scale of perceived social support. Journal of personality assessment. 1988;52(1):30–41.

42. Group E. EuroQol-a new facility for the measurement of health-related quality of life. Health policy. 1990;16(3):199–208.

43. Brady MJ, Cella DF, Mo F, Bonomi AE, Tulsky DS, Lloyd SR, et al. Reliability and validity of the Functional Assessment of Cancer Therapy-Breast quality-of-life instrument. Journal of clinical oncology. 1997;15(3):974–86.

44. Alvi MH, Shiri T, Iqbal N, Husain MO, Chaudhry I, Shakoor S, et al. Cost-effectiveness of a culturally adapted manual-assisted brief psychological intervention for self-harm in Pakistan: a secondary analysis of the culturally adapted manual-assisted brief psychological randomized controlled trial. Value in health regional issues. 2022;27:65–71.

45. Cro S, Morris TP, Kenward MG, Carpenter JR. Sensitivity analysis for clinical trials with missing continuous outcome data using controlled multiple imputation: a practical guide. Statistics in medicine. 2020;39(21):2815–42.

46. Fenwick E, Byford S. A guide to cost-effectiveness acceptability curves. The British Journal of Psychiatry. 2005;187(2):106–8.

47. Pichon-Riviere A, Drummond M, Palacios A, Garcia-Marti S, Augustovski F. Determining the efficiency path to universal health coverage: cost-effectiveness thresholds for 174 countries based on growth in life expectancy and health expenditures. The Lancet Global Health. 2023;11(6):e833–e42.

48. Husereau D, Drummond M, Petrou S, Carswell C, Moher D, Greenberg D, et al. Consolidated health economic evaluation reporting standards (CHEERS) statement. Bmj. 2013;346.

49. Franklin M, Lomas J, Walker S, Young T. An educational review about using cost data for the purpose of cost-effectiveness analysis. Pharmacoeconomics. 2019;37(5):631–43.

50. Means AR, Kemp CG, Gwayi-Chore M-C, Gimbel S, Soi C, Sherr K, et al. Evaluating and optimizing the consolidated framework for implementation research (CFIR) for use in low-and middle-income countries: a systematic review. Implementation Science. 2020;15(1):17.

51. Murray E, Treweek S, Pope C, MacFarlane A, Ballini L, Dowrick C, et al. Normalisation process theory: a framework for developing, evaluating and implementing complex interventions. BMC medicine. 2010;8(1):63.

52. King N, Brooks J. Thematic analysis in organisational research. The SAGE handbook of qualitative business and management research methods: Methods and challenges. 2018;2:219–36.

53. Nadin S, Cassell C. 22 Using Data Matrices. Essential guide to qualitative methods in organizational research. 2004:271.

54. Michie S, Atkins L, West R. The behaviour change wheel: a guide to designing interventions: Silverback Publishing; 2014.

55. Valenstein-Mah H, Greer N, McKenzie L, Hansen L, Strom TQ, Wiltsey Stirman S, et al. Effectiveness of training methods for delivery of evidence-based psychotherapies: A systematic review. Implementation Science. 2020;15(1):40.

56. Kauth MR, Sullivan G, Blevins D, Cully JA, Landes RD, Said Q, et al. Employing external facilitation to implement cognitive behavioral therapy in VA clinics: a pilot study. Implementation Science. 2010;5(1):75.

57. Flodgren G, Parmelli E, Doumit G, Gattellari M, O’Brien MA, Grimshaw J, et al. Local opinion leaders: effects on professional practice and health care outcomes. Cochrane Database of Systematic Reviews. 2011(8).

58. Giguère A, Zomahoun HTV, Carmichael P-H, Uwizeye CB, Légaré F, Grimshaw JM, et al. Printed educational materials: effects on professional practice and healthcare outcomes. Cochrane Database of Systematic Reviews. 2020(8).

59. Michie S, Van Stralen MM, West R. The behaviour change wheel: a new method for characterising and designing behaviour change interventions. Implementation science. 2011;6(1):42.

60. Atkins L, Francis J, Islam R, O’Connor D, Patey A, Ivers N, et al. A guide to using the Theoretical Domains Framework of behaviour change to investigate implementation problems. Implementation science. 2017;12(1):77.

61. Cenit-García J, Buendia-Gilabert C, Contreras-Molina C, Puente-Fernández D, Fernández-Castillo R, Garcia-Caro MP, editors. Development and psychometric validation of the breast Cancer stigma assessment scale for women with breast Cancer and its survivors. Healthcare; 2024: MDPI.

62. Lee T-Y, Hsing S-C, Li C-C. An improved stress-scale specifically designed to measure stress of women with newly diagnosed breast cancer. International journal of environmental research and public health. 2021;18(5):2346.

63. Christophe V, Duprez C, Congard A, Antoine P, Lesur A, Fournier E, et al. The subjective experience of young women with non-metastatic breast cancer: the Young Women with Breast Cancer Inventory. Health and quality of life outcomes. 2015;13(1):73.

64. Radwin Lea. Cancer Patient Optimism Scale (CPOS). Boyle GJ, Matthews G, Saklofske DH, editors. San Diego: Academic Press; 2005.

65. Heitzmann CA, Merluzzi TV, Jean-Pierre P, Roscoe JA, Kirsh KL, Passik SD. Assessing self-efficacy for coping with cancer: development and psychometric analysis of the brief version of the Cancer Behavior Inventory (CBI-B). Psycho-oncology. 2011;20(3):302–12.

66. Robinson BC. Validation of a caregiver strain index. Journal of gerontology. 1983;38(3):344–8.

67. Stubbings S, Robb K, Waller J, Ramirez A, Austoker J, Macleod U, et al. Development of a measurement tool to assess public awareness of cancer. British journal of cancer. 2009;101(2):S13–S7.

68. Larkin M, Boden ZV, Newton E. On the brink of genuinely collaborative care: experience-based co-design in mental health. Qualitative health research. 2015;25(11):1463–76.

69. Attkisson C, Greenfield T. The client satisfaction questionnaire (CSQ) scales. Outcome assessment in clinical practice. The Client Satisfaction Questionnaire (CSQ) Scales Outcome Assessment in Clinical Practice: Williams & Wilkins; 1995.

70. Johnson BS, Shepard S, Torgeson T, Johnson A, McMurray M, Vassar M. Using Google Trends and Twitter for prostate cancer awareness: a comparative analysis of prostate cancer awareness month and breast cancer awareness month. Cureus. 2021;13(2):e13325.

71. Sánchez J, Rush RD, Rothmiller SJ, Tansey TN, Crespo-Jones M, Chan F. A factor analytic evaluation of the Self-Stigma Scale-Short (SSS-S) among psychosocial clubhouse members in the United States. Psychiatry Research. 2020;286:112836.

72. Schwarzer R, Jerusalem M. Generalized self-efficacy scale. J Weinman, S Wright, & M Johnston, Measures in health psychology: A user’s portfolio Causal and control beliefs. 1995;35(37):82–003.

73. R Core Team. R: A language and environment for statistical computing (Version 3.6.1) [Computer software]. R Foundation for Statistical Computing. 2019.

74. Brennan SE, McKenzie JE, Turner T, Redman S, Makkar S, Williamson A, et al. Development and validation of SEER (Seeking, Engaging with and Evaluating Research): a measure of policymakers’ capacity to engage with and use research. Health research policy and systems. 2017;15(1):1.

